# Longitudinal CyTOF Profiling Identifies Immunophenotypic and Phosphoproteomic Changes in Acute Myeloid Leukemia Following Venetoclax plus Azacitidine Therapy

**DOI:** 10.64898/2026.12.16.26370497

**Authors:** Ida Vänttinen, Stein-Erik Gullaksen, Monica Hellesøy, Joseph Saad, Sturla Grøndal, Guangrong Qin, Bahar Tercan, Oriol Castells, Sari Kytölä, Tanja Ruokoranta, Caroline Heckman, Vésteinn Thorsson, Heikki Kuusanmäki, Bjørn Tore Gjertsen, Mika Kontro

## Abstract

The combination treatment with BCL-2 inhibitor venetoclax and azacitidine (Ven+Aza) has improved response and survival outcomes for elderly patients with acute myeloid leukemia (AML), yet treatment resistance and relapse affect many patients. Here, we utilized single-cell Cytometry by time-of-flight (CyTOF) with 43 phenotypic and intracellular markers to longitudinally profile 93 adult patients with AML who underwent Ven+Aza treatment in the prospective VenEx trial (clinicaltrials.gov NCT04267081). Phosphorylation levels of Ataxia telangiectasia and Rad3-related (ATR) kinase, a key activator of the DNA damage response and replication stress pathway, discriminated non-responders from responders at pre-treatment. Phosphorylated ATR (pATR) remained consistently elevated in the leukemic blasts of non-responders during the first 15 days of Ven+Aza treatment. By contrast, responders exhibited higher levels of immune cells at pre-treatment, particularly CD4 T cells and CD3 double negative T cells, where an increase in NF-κB phosphorylation (pNF-κB) was associated with durable remission. At relapse, the initially responding patients showed reduced levels of B cells, and increased expression of surface proteins CD14, CD15, and CD56 on AML blasts. Collectively, this study highlights the utility of CyTOF for longitudinal profiling of AML patients in a clinical trial context, revealing insights into the dynamics of malignant and immune cells during Ven+Aza therapy.

## Introduction

The BCL-2 inhibitor venetoclax (Ven) in combination with the hypomethylating agent (HMA) azacitidine (Aza) has reshaped the treatment paradigm of acute myeloid leukemia (AML) ^1,2^. AML is an aggressive hematopoietic malignancy driven by diverse genetic abnormalities that promote the expansion of leukemic myeloid progenitors (blasts) in the bone marrow (BM) ^3^. While the combinations of Ven and HMAs provide the standard first-line treatment for newly diagnosed older or chemotherapy-ineligible patients with AML ^1,2^, their use as salvage therapy for relapsed or refractory (R/R) patients is expanding ^4–11^. Furthermore, owing to its favorable safety profile, the efficacy of Ven+Aza is evaluated in younger, chemotherapy eligible adults with promising clinical results ^12^. Despite the successful response and survival rates with BCL-2 inhibition ^1,2,13^, high resistance and relapse rates continue to limit long-term survival, particularly in R/R AML ^4,9–11,14^. The mechanisms driving acquired resistance under therapeutic pressure remain incompletely understood, limiting opportunities for therapeutic intervention.

Single-cell methods, when combined with longitudinal monitoring, hold the promise of shedding light on the evolution of drug resistance. Cytometry by time-of-flight (CyTOF) enables simultaneous quantification of over 50 surface and intracellular proteins at the single-cell level ^15,16^, making it ideal for deciphering the functional heterogeneity underlying cancer. Accordingly, CyTOF has been widely applied in the characterization of functional signaling states within distinct immune and progenitor cell populations in hematological malignancies, revealing clinically valuable associations ^7,17–25^. Tislevoll et al. profiled signaling in patients with AML before and during induction chemotherapy. A decrease in ERK1/2 and p38 MAPK phosphorylation during the first 24 hours predicted longer five-year overall survival ^17^. Similarly, Gullaksen et al. showed that intracellular signaling response in chronic myeloid leukemia just hours after initiation of tyrosine kinase inhibitor therapy predicted outcomes after 12 months ^26^. In AML, however, the phosphoproteomic dynamics in leukemic and immune cells induced by Ven-HMA and their association with clinical outcomes remain largely unexplored.

We therefore utilized CyTOF with 43 markers to profile 241 BM and peripheral blood (PB) samples collected longitudinally across up to four timepoints from 93 adult patients with AML who received Ven+Aza treatment in the Finnish VenEx trial (NCT04267081). To characterize the cellular composition of each sample, we applied unsupervised clustering to 37 million cells collected by CyTOF and identified the major myeloid and lymphoid populations based on the surface protein expression. Following this, the immunophenotypes and intracellular protein profiles at pre-treatment were correlated with clinical outcomes and tracked for changes following the first cycle of Ven+Aza and relapse to elucidate the behavior of malignant and immune cells in response to treatment.

## Methods

### AML patient cohort and treatment

The study cohort consists of 93 adult patients with AML who received treatment with venetoclax plus azacitidine (Ven+Aza) in the Finnish AML Group prospective, multicenter, phase II VenEx trial (clinicaltrials.gov NCT04267081) (**Figure 1A-B**). Patients with newly diagnosed (ND), relapsed/refractory (R/R) and previously treated secondary AML (sAML) were included. Ven+Aza was administrated in three 28-day cycles, with Ven shortened to 14-21 days in responders. Those who did not achieve CR, CRh, CRi, or MLFS across the three treatment cycles were classified as refractory (RD). **Supplementary table 1** summarizes the patient characteristics, including response and survival outcomes, and longitudinal CyTOF data availability. Further details about the cohort can be found in prior publications ^27,28^.

**Figure 1.**
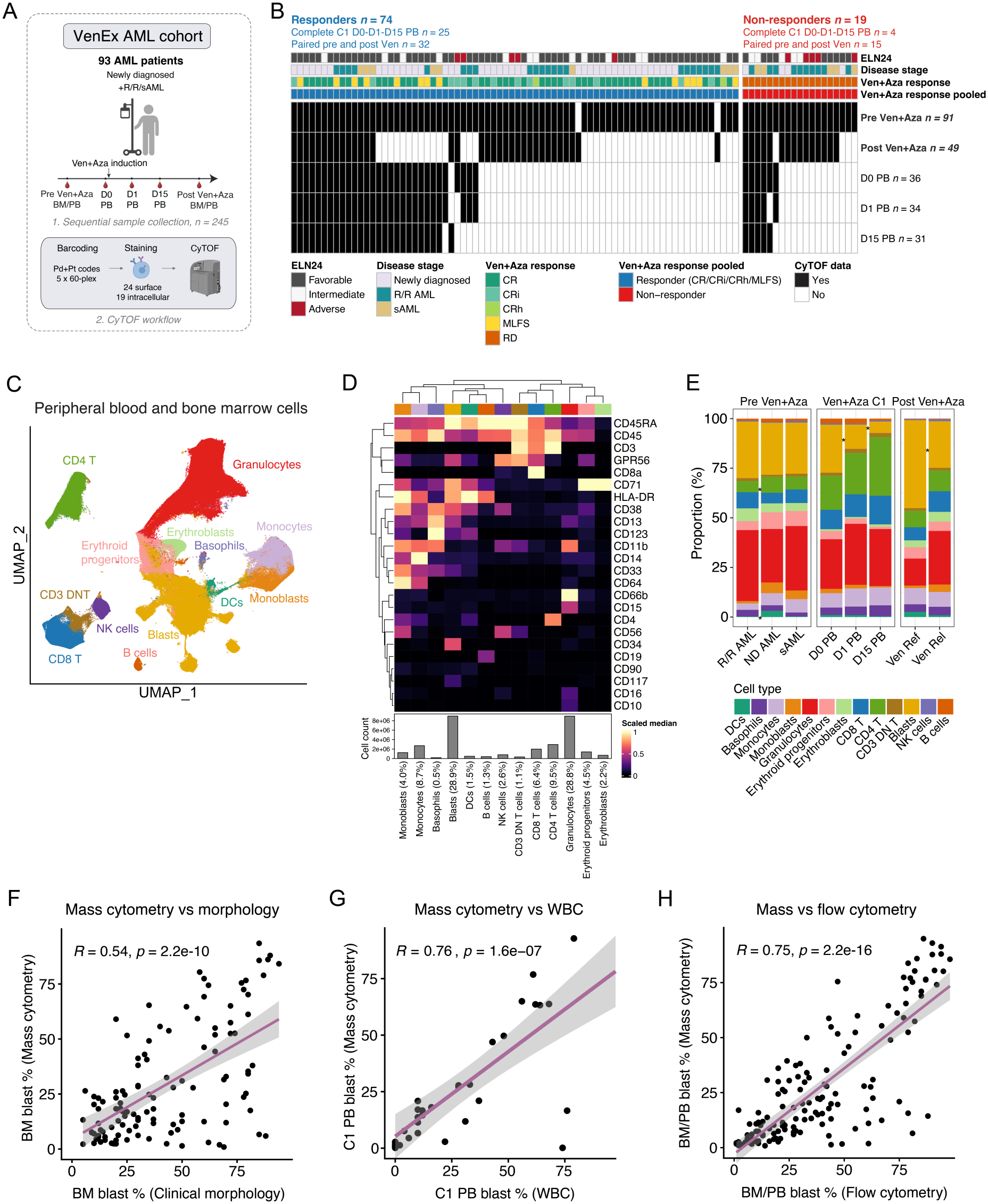
Mass cytometry profiling of the VenEx AML trial cohort. A) Overview of the study. 245 BM and PB samples from 93 AML patients and healthy individuals (n=4) were multiplexed using palladium- and cisplatin-based barcoding. The barcode pools were stained with 43 myeloid and lymphoid cell surface and intracellular metal-conjugated antibodies followed by mass cytometry analysis. B) Summary of the patient cohort and CyTOF data availability. C) UMAP projection of the cellular composition of BM and PB in AML and healthy. Unsupervised clustering was performed based on surface expression for 24 markers and clusters were annotated by known hematopoietic markers. D) Heatmap showing the cluster-specific surface phenotypes and the relative proportions of each cluster. E) Average cell composition assessment by AML subgroups and treatment timepoints. F-H) Spearman correlation of mass cytometry and H) clinical morphology - derived blast proportions in pre- and post-treatment BM, G) WBC-derived blast proportions in cycle 1 PB samples, H) flow cytometry-derived blast proportions in pre- and post-treatment BM and PB samples. AML, Acute myeloid leukemia; R/R, Relapsed/refractory; sAML, Secondary AML; BM, Bone Marrow; PB, Peripheral blood; Pd, Palladium; Pt, Platinum; CyTOF, Cytometry by time-of-flight; ELN24, European Leukemia Net 24; CR, Complete remission; CRi, Complete remission with incomplete hematologic recovery; CRh, Complete remission with partial hematologic recovery; MLFS, Morphologic leukemia-free state; RD, Refractory disease; WBC, white blood cell count.

### CyTOF sample collection

Longitudinal samples for CyTOF were collected before Ven+Aza (n=91) and at relapse from initially responding patients (n=34) or at end of treatment from those remaining refractory (n=15). These samples were primarily BM (pre-treatment n=87/91, post-treatment n=37/49) with PB collected when BM sampling was not feasible (pre-treatment n=4/91, post-treatment n=12/49). In addition, serial PB samples were collected during cycle 1 of Ven+Aza from a subset of patients (D0, n=36; D1, n=34; D15, n=31). PB samples from healthy donors (n=4) were also included. All samples were collected after written informed consent in accordance with the Declaration of Helsinki. The study was approved by the Ethics Committee of Helsinki University Hospital (HUS/3235/2019).

### Sample processing and barcoding for mass cytometry

Whole BM aspirates and PB samples (n=245) were fixed upon collection using PROT1 proteomic stabilizer (SmartTube Inc.) and stored at –80 °C. Subsequently, the samples were thawed for erythrocyte lysis according to the Thaw-Lyse protocol (SmartTube Inc.) and refrozen at –80 °C. The fixed samples were thawed on ice for multiplexing using Cell-ID 20-Plex Palladium Barcoding Kits (Standard BioTools Inc., USA) in combination with in-house prepared cisplatin isotope barcodes (^194^Pt/^195^Pt, ^194^Pt/^196^Pt and ^194^Pt/^198^Pt). First, up to 3x10^6^ cells per sample were palladium-barcoded into 15 x 20-plexes, which were further labeled with cisplatin isotopes and pooled into five up to 60-plex pools. Each 20-plex included the same AML reference sample (a pool of BM and PB samples from 26 patients from all time-points) to control for batch effects. Each 60-plex also contained a healthy control sample. All serial D0–D15 PB samples and, whenever possible, paired pre- and post-treatment samples from the same patient were included in the same batch to minimize technical and within-patient variability.

### Antibody panel and sample staining

24 cell surface and 19 intracellular metal-conjugated antibodies were used, including functional markers p-ATR(Ser428), p-STAT3(Tyr705), p-STAT5(Tyr694), p-NF-κB(Ser529), p-p38(Thr180/Tyr1829, and p-ERK1/2(Thr202/Tyr204) **(Supplementary table 2**). Antibodies were mostly received pre-conjugated. In-house conjugation was done using the X8 MaxPar (Standard Bio-Tools Inc., USA) and Ionpath MIBItag conjugation kits according to the manufacturer’s instructions. To reduce staining batch-effects, antibody master mixes were prepared in advance and stored at –80°C ^29^. A modified protocol from Standard Biotools was applied in staining. Briefly, sample pools were thawed on ice, washed with MaxPar Cell Staining Buffer (CSB, Standard Biotools Inc., USA) and incubated in CSB with Fc receptor blocking reagent (#130-059-901, Miltenyi Biotec, Germany) and heparin (240 iU/ml) for 15 minutes at RT. After several washes, cells were stained with surface antibodies **(Supplementary table 2**) on a shaker for 30 minutes at room temperature. Following three washes with CSB, cells were pre-cooled on ice for 10 minutes and permeabilized with ice-cold 100% methanol on ice for 15 minutes. After several washes, cells were resuspended in CSB containing Fc block and heparin and then stained with intracellular antibodies (**Supplementary table 2)** as described above. Cells were washed twice and incubated in PBS with MaxPar Cell-ID Intercalator-Ir (Standard Bio-Tools Inc., USA) and 4% PFA overnight at 4°C. The following day, cells were filtered, washed with CSB and MaxPar Cell Acquisition Solution Plus (CAS Plus, Standard Bio-Tools Inc., USA) and counted. 5–6x10^5^ cells per ml were pelleted in 5 mL polypropylene tubes. Upon data acquisition on a CyTOF XT Mass Cytometer (Standard Biotools Inc., USA) was tuned according to start-up procedure, cell pellets were resuspended in CAS Plus supplemented with 1:9 EQ™ 6 Calibration Beads (Standard Bio-Tools Inc., USA). The acquisition rate was maintained under 300 events per second to reduce clogging and doublet formation. Around 37 million cells were analyzed in total.

### CyTOF data pre-processing

Raw ion signals were automatically normalized to the equilibration beads using a Standard Bio-Tools normalization software. The normalized data were then pre-gated in Cytobank to obtain singlet events following a modified standard gating strategy from Bagwell et al. ^30^ (**Supplementary Figure 1**). The pre-gated data were subsequently de-barcoded and compensated against a compensation bead assay using the R package CATALYST ^31^. Batch correction was implemented using the CyCombine R package ^32^ followed by a standard arcsinh cofactor-5 transformation of the data to stabilize variance in ion signals.

### Unsupervised clustering and cell typing

A total of ∼37 million cells from AML and healthy samples (n=245) were clustered based on cell surface expression for 24 markers using the unsupervised FastPhenoGraph (FastPG) algorithm (k=15) ^33^. To minimize patient-specific clustering, particularly among the leukemic blast populations, phenotypically similar clusters were manually curated into 13 broader populations. Clusters were visualized in a heatmap, and hierarchically related clusters were merged. Uniform Manifold Approximation and Projection (UMAP) ^34^ (k=15) was simultaneously used to guide the cluster merging and cell typing. The 13 clusters were annotated based on cell surface expression. To validate the cell typing approach, CyTOF-derived clusters were correlated with comparable flow cytometry-based immunophenotyping and clinical BM morphology and white blood count (WBC) data when available for the same samples.

### Statistical analysis

The median intracellular and cell surface protein expression of all cells within each cluster was calculated for each patient timepoint-wise. Cluster proportions were calculated as percentage of all cells per patient per timepoint. These measures were compared between Ven+Aza responders (n=72) and non-responders (n=19) at baseline and across cycle 1 (n=29) using appropriate unpaired statistical tests. Paired pre-treatment and relapse samples (n=32) were compared using paired statistical tests. To ensure sufficient number of cells in statistical analyses, clusters of less than 10 cells per patient were excluded. Univariate cox proportional hazards regression model was used to estimate associations with overall survival. All analyses were conducted using R version 4.6.0 or Python version 4.4.7.

### Clinical and flow cytometry-based immunophenotyping data

White blood counts (WBC) were measured as part of routine clinical diagnostics on D0 and D1 of the first cycle of Ven+Aza therapy. BM blast percentages were determined by morphological assessment in the clinic and by flow cytometry in our research laboratory^27^. These clinical and immunophenotyping data were used to validate the CyTOF-derived cell type proportions.

## Results

### AML patient cohort and CyTOF workflow

The study cohort and CyTOF workflow are outlined in **Figure 1A-B**. The cohort consists of 93 patients with AML (ND n=47, R/R n=32, and sAML n=14) who received treatment with Ven+Aza in the multi-center phase II clinical trial VenEx ^27^. Of the 93 patients, 74 responded (CR/CRh/CRi/MLFS) and 19 were non-responders (RD) across three treatment cycles of Ven+Aza. BM or PB samples for CyTOF were collected before Ven+Aza (n=91) and longitudinally either at relapse from initially responding patients (n=34) or at the end of treatment from refractory patients (n=15). In addition, serial PB samples were collected during the first Ven+Aza cycle at D0 (N=36), D1 (n=34), and D15 (n=31). All 241 AML samples together with four healthy PB samples were multiplexed using cisplatin and palladium barcodes, stained for 43 myeloid and lymphoid cell surface and intracellular proteins, and analyzed by CyTOF mass cytometry across five batches. Detailed patient information is provided in **Supplementary Table 1**.

### Unsupervised clustering reveals the cellular composition of BM and PB from patients with AML and healthy individuals

A total of ∼37 million single cells from AML and healthy samples acquired by CyTOF were clustered based on the expression of 24 cell surface markers using the unsupervised FastPhenoGraph (FastPG) algorithm (**Supplementary Figure 2A-B)**. To minimize patient-specific clustering, particularly among the heterogeneous AML blasts, phenotypically similar clusters were curated into 13 broader cell types (**Figure 1C**). The clusters were combined based on their hierarchical similarity in heatmap **(Supplementary Figure 2A)** and spatial proximity in UMAP (**Supplementary Figure 2C)**. The 13 clusters were identified by known hematopoietic surface markers and their combinations as blasts (CD34^+^CD117^+^CD38^+^) monoblasts, monocytes, erythroid progenitors, erythroblasts, CD4 T cells, CD8 T cells, CD3 double negative T cells (CD3^+^CD4^-^CD8^-^ T), NK cells, B cells, granulocytes, basophils, and dendritic cells (**Figure 1C-D**). The heatmap in **Figure 1D** presents the surface expression profiles for the 13 identified clusters and their relative proportions in the dataset, with blasts representing the most abundant population, followed by granulocytes (**Figure 1D)**. Since the cohort comprised both untreated and previously treated patients across several timepoints, the average cluster proportions were further compared group- and timepoint-wise **Figure 1E**. As expected, in longitudinal samples from 29 patients, the blast percentage declined progressively during the first cycle of Ven+Aza, from baseline to D1 and from D1 to D15 (both *p*<0.05). (**Figure 1E)**.

To assess the specificity of our cell typing approach to detect leukemic blasts only in AML patient samples, we overlaid PB cells from AML and healthy donors in the same UMAP. **Supplementary Figure 2D** shows that the cells annotated as blasts were restricted to AML samples. To further validate the cell classification approach, we correlated the cluster proportions with other comparable cellular data available for the same samples, including flow cytometry-based immunophenotyping data for blasts and clinical BM morphology and white blood counts (WBC) (**Figure 1F-H, Supplementary figure 2E)**. The proportions of blasts in pre- and post-treatment BM samples defined by CyTOF showed a positive correlation with those defined by the BM morphology (*R*=0.54, *p*=2.2x10^-10^; **Figure 1F**). The respective correlations were even stronger with WBC data (PB) (*R*=0.76, *p*=1.6x10^-7^) and flow cytometry-based measurements in BM and PB samples (*R*=0.75 *p*=2.2x10^-16^) (**Figure 1G-H**). Similarly, the proportions of total lymphocytes, neutrophils, monocytes, and basophils in the PB samples measured by CyTOF correlated strongly with routine clinical WBC data (*R*=0.42-0.96, *p*<0.01) (**Supplementary figure 2E).** Together, these findings indicate that unsupervised clustering of CyTOF data followed by manual annotation can be reliably used to characterize the cellular composition of BM and PB samples from patients with AML.

### Increased levels of T cells and reduced phospho-ATR in blasts are associated with a response to Ven+Aza therapy

Following the cell typing, we evaluated the correlation of pre-treatment cluster proportion or intracellular protein expression with response to Ven+Aza in 91 AML patients. Responders, or those who achieved CR, CRh, CRi, or MLFS within the three treatment cycles of Ven+Aza, had significantly higher proportions of CD3 double negative T cells, CD4 T cells, CD64^bright^CD14^dim^ monoblasts, and CD64^dim^CD14^bright^ monocytes (*p*<0.05) (**Figure 2A**). The proportions varied slightly between newly diagnosed, R/R, and secondary AML patient groups, though the patterns overall remained consistent with the full cohort analysis (**Supplementary Figure 3A**).

**Figure 2.**
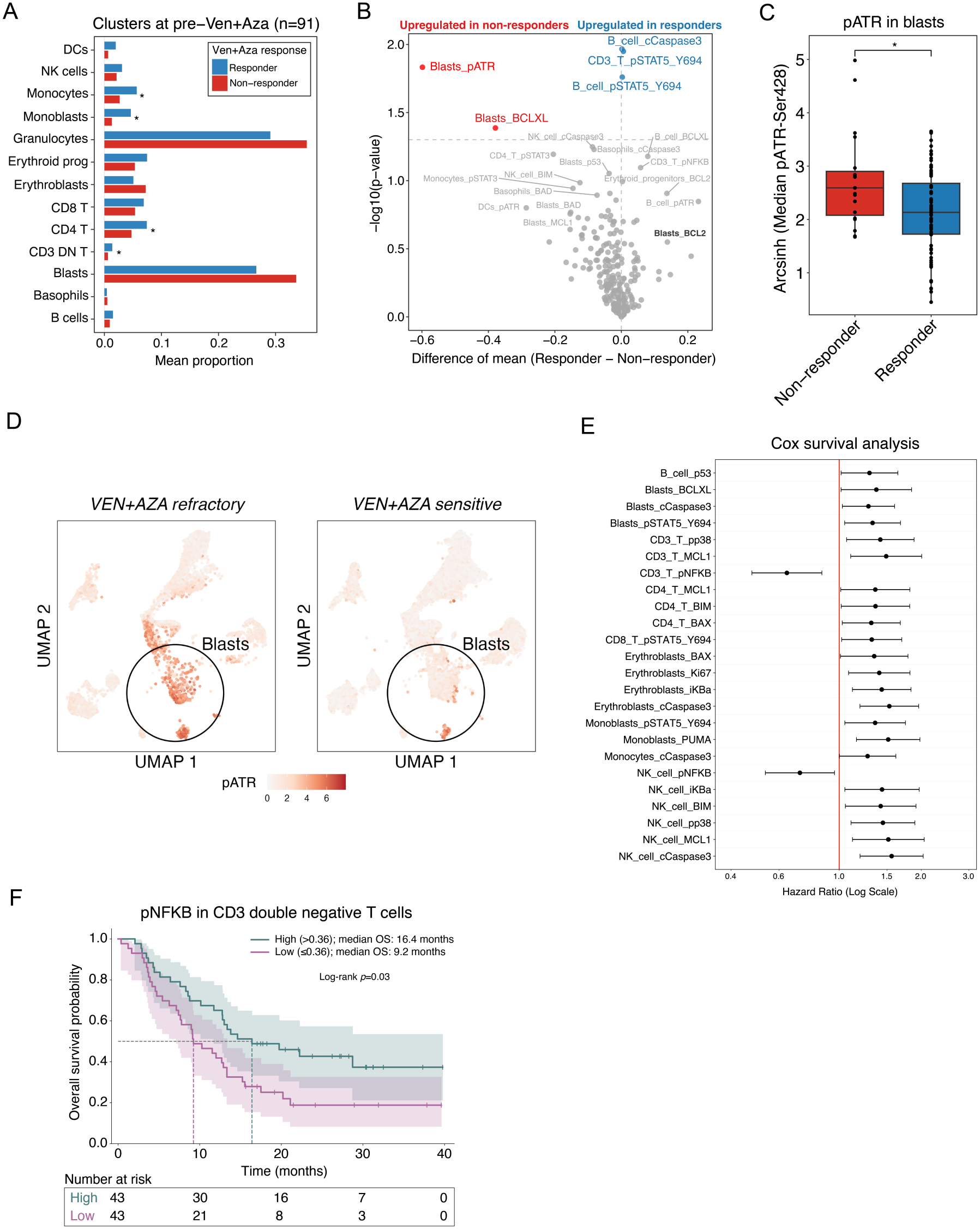
Elevated phospho-ATR in AML blasts is associated with a refractory response to Ven+Aza. A) Pre-Ven+Aza cluster proportions (mean % of all cells) of responders and non-responders in 91 AML patients. B) Differential cluster-specific intracellular protein expression between Ven+Aza responders and non-responders in 91 AML patients. The difference in means is shown on x-axis and log p-values on y-axis. Significant genes are colored in red (up in non-responder) or blue (up in responder). P-values were obtained using Wilcoxon rank-sum test (not adjusted). C) pATR median expression in the AML blasts of non-responders and responders. Wilcoxon rank-sum test was used to calculate the p-value. D) Two AML patients with high or low pre-treatment pATR visualized side-by side in UMAPs. E) Forest plot presenting significant (*p*<0.05) log transformed hazard ratio (HR) estimates from univariate Cox proportional hazards regression model using cluster-specific median intensities at pre-treatment. Variables with HR > 1 indicate inferior survival outcomes and HR < 1 are indicative of more favorable outcomes. F) Kaplan–Meier overall survival analysis of patients stratified into higher or lower cohort median NF-κB phosphorylation in CD3 double-negative T cells. \**P*≤0.05.

Only few intracellular proteins were found differentially expressed in responders vs non-responders (**Figure 2B)**. Among these, phosphorylated ATR (pATR-Ser428) and BCL-XL were significantly increased in Ven+Aza refractory patient blasts (*p*<0.05, not adjusted; **Figure 2B-D**). These findings highlight potential survival mechanisms underlying resistant AML blasts. The side-by-side UMAPs in **Figure 2D** further elucidate the difference in pATR levels for two index patients with either a refractory or sensitive response to Ven+Aza. Notably, the highest overall pATR levels were detected in the leukemic blasts when compared across the cell populations **(Supplementary Figure 3B)**.

To identify predictors of survival outcomes we utilized univariate Cox proportional hazards models (**Figure 2E**). Consistent with treatment outcomes, a higher median BCL-XL expression in blasts was also associated with inferior survival outcomes (HR=1.37, *p*=0.04) (**Figure 2E**). Among the significant variables identified by the Cox model (*p*<0.05, not adjusted for multiple testing), only two were associated with longer overall survival (OS) outcomes. These included increased baseline NF-κB phosphorylation in both CD3 DN T cells (HR=0.64, *p*=0.003) and NK cells (HR=0.72, *p*=0.03). As shown in **Figure 2F**, when patients were stratified by the cohort median for baseline NF-κB phosphorylation in CD3 DN T cells, median OS was 16.4 months in the high pNF-κB group and 9.2 months in the low pNF-κB group (log-rank *p* = 0.03). Given the fundamental role of NF-κB signaling in the survival, proliferation, and cytotoxicity of T and NK cells ^35,36^, higher NF-κB phosphorylation in these lymphocyte populations may reflect enhanced immune activity.

### Ven+Aza induces distinct blast cell and intracellular protein expression patterns in responders and non-responders

Early treatment response evaluation through phosphoproteomic profiling has been reported to predict survival outcomes following chemotherapy. We therefore evaluated the immediate cellular and phospoprotein responses to Ven+Aza by analysing the serial PB samples collected from 29 AML patients up to day 15 of cycle 1. As opposed to the pre-treatment cohort, where BM blasts showed no difference according to response, the blast percentage remained consistently higher in PB of non-responders (n=4) across D0, D1 and D15 (D0 and D1 *p*<0.05, D0 vs D15 *p*<0.01; **Figure 3A)**. CD4 and CD8 T cells instead were more abundant in responders (n=25) on D0 and D1 (*p*<0.01) (**Figure 3B)**. Already 24 hours after Ven+Aza therapy the levels of blasts reduced in both groups, though the reduction was more pronounced in responders and continued up to D15 (3-timepoint Friedman test in responders, *p*<0.05). (**Figure 3A**). Consistent with this, the ratio at which the blasts reduced within the first 24 hours of treatment was significantly higher in those who achieved CR/CRh/CRi/MLFS, indicating a more rapid reaction to the therapy in these patients (*p*<0.01) (**Figure 3C**). This more rapid early blast reduction also translated into longer survival outcomes (log-rank *p*=0.0017) (**Supplementary Figure 3C**). Notably, CyTOF was able to detect PB blasts in responders even at D15 of Ven+Aza despite the rapid reduction of blasts followed by treatment initiation. As residual AML cells and measurable residual disease (MRD) following remission are strong independent predictors of relapse ^37,38^, we investigated whether higher D15 blast proportions among responders were associated with shorter OS or progression free survival (PFS). However, no significant associations were observed.

**Figure 3.**
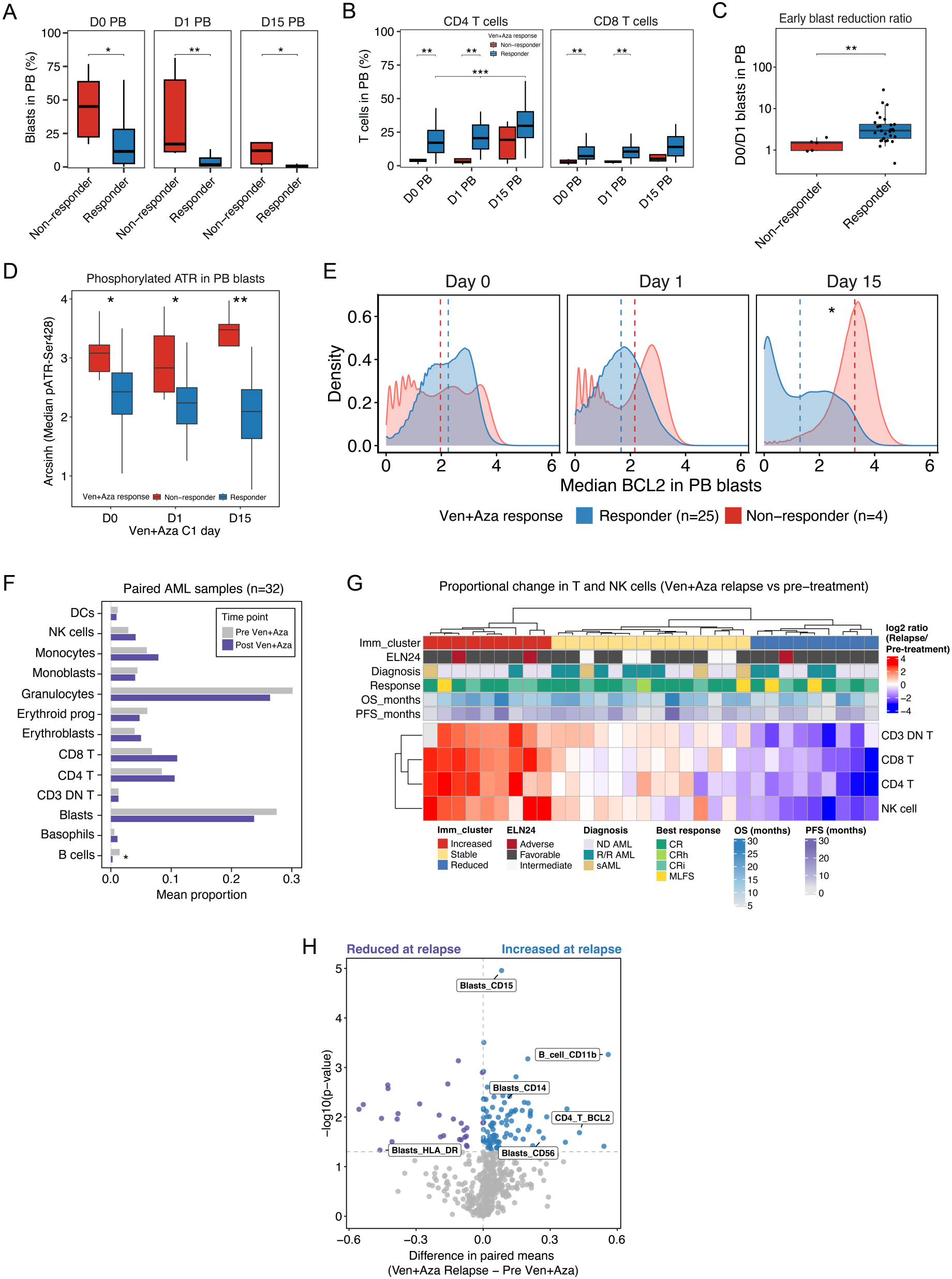
Dynamics of blasts and immune cells during Ven+Aza treatment cycle 1 and at relapse. A) PB blasts across D0, and D1 and D15 of Ven+Aza therapy in responders and non-responders. Statistical significance was assessed using the Wilcoxon rank-sum test. B) CD4 and CD8 T cell cluster proportions between responders and non-responders in serial PB samples. P-values were calculated using the Wilcoxon rank-sum and Friedman tests. C) Early blast reduction ratio from day 0 to day 1 (log scaled) in Ven+Aza non-responders and responders. P-value was calculated using the Wilcoxon rank-sum test. D) Median phospho-ATR levels across D0, D1, and D15 PB blasts according to response to Ven+Aza. E) Ridge plots showing BCL-2 protein dynamics in blasts during the first 15 days of treatment with Ven+Aza grouped by response to Ven+Aza. The blue and red dashed vertical lines indicate median BCL-2 expression in responders and non-responders, respectively. F) Comparison of cluster proportions (mean % of total cells) between paired pre-Ven+Aza and relapse samples from 32 AML patients. G) Hierarchical clustering of patients based on the log2 fold change of the proportions of T and NK cell clusters between relapse and pre-treatment samples. Immune clusters (Imm_cluster) were classified as increased (red), stable (yellow) and reduced (blue) at relapse following cluster hierarchies. H) Differential analysis of cluster-specific surface and intracellular protein expression between paired pre-treatment and relapse samples from 32 AML patients. The x-axis shows the mean difference in protein expression between relapse and pre-treatment samples, and the y-axis shows the p-values. Reduced expression is colored in purple while increased expression is in blue. \**P*≤0.05, \*\**P*≤0.01, \*\*\**P*≤0.001. ND AML, newly diagnosed AML; R/R AML, relapsed/refractory AML; sAML, secondary AML; ELN24, European LeukemiaNet 2024.

To understand, how Ven+Aza impacts on the intracellular phosphoprotein levels, we compared the overall cluster-specific intracellular changes between D0 vs D1 and D0 vs D15 separately within responders and non-responders (**Supplementary Figure 3D**). While responders showed a reduction in several proteins pre-treatment vs D1 and pre-treatment vs D15, including BCL2, non-responders remained more stable, though limited number of patients in the non-responding cohort (n=4) limits this finding (**Supplementary Figure 3D)**. We then restricted the timepoint-wise comparison to the blast compartment of responders and non-responders. Elevated pATR levels remained consistently higher in non-responders relative to responders across D0, D1 and D15 of Ven+Aza cycle 1 (*p*<0.05 at each time point, **Figure 3D**), aligning with the pre-treatment cohort (**Figure 2B-D**). In addition, changes occurred in the levels of BCL-2 protein expression in PB blasts, with lower median levels already observed at D1 and a more pronounced reduction by D15 in responders (*p*<0.05), while no such decrease was observed in non-responders (**Figure 3E)**.

### Ven+Aza relapsed blasts exhibit increased expression of CD14, CD15 and CD56

To define cellular adaptations associated with treatment induction or disease progression, we compared the cell composition between sample pairs collected from responders before Ven+Aza and at relapse (n=32) (**Figure 3F**). Only B cells showed a significant reduction at relapse (*p*<0.05) (**Figure 3F**), aligning with prior reports by Kim et al. ^39^ and Nagasaki et al. ^40^, indicating that B cells are sensitive to BCL2 inhibition. To characterize patient subgroups with similar cellular adaptations at relapse, we calculated the ratio of cell proportions at relapse compared to their pre-treatment counterparts for each patient and visualized them using hierarchical clustering (**Supplementary Figure 3E**). The patterns in cell composition varied substantially between patients. Because reduced T cell levels have previously been reported in scRNAseq data from patients with relapsed AML ^41^, we next restricted the clustering to CD4 T, CD8 T, CD3 DN T, and NK cells. This analysis revealed three distinct patient clusters with increased, stable, or reduced lymphocyte populations at relapse (**Figure 3G**), suggesting that patients treated with Ven+Aza exhibit distinct immune cell remodeling in response to therapy or during disease progression.

We then examined changes in surface and intracellular protein expression at acquired resistance. This paired analysis revealed increased expression of the myeloid differentiation markers CD14 and CD15, and the cell adhesion molecule CD56, on AML blasts at relapse (p<0.05, not adjusted) **(Figure 3H)**. While no significant changes in BCL-2, BCL-XL, or MCL-1 expression were detected in blasts, an upregulation of BCL-2 was identified in CD4 T cells at relapse (**Figure 3H**). Notably, BCL-2 inhibition has previously been shown to induce BCL-2 expression in several T cell subsets ^40,42^. Altogether these findings suggest that while blasts may adapt more differentiated phenotypes with increased CD14 and CD15 at relapse, BCL-2 is differently regulated in immune cells compared to AML blasts.

## Discussion

Despite improved outcomes with Ven+HMA therapy in AML, primary and acquired resistance remain major barriers to cure, with approximately 30% of previously untreated patients failing to respond and most responders eventually relapsing ^1,2^. Using 43-dimensional mass cytometry to profile a longitudinal clinical trial cohort consisting of 93 AML patients, this study identified distinct phosphorylation cell states and phenotypic features associated with Ven+Aza response, resistance, and relapse, providing insights into the dynamic landscape of AML under venetoclax-therapy.

Our analysis revealed elevated ATR phosphorylation (pATR) in the blasts of refractory patients at baseline. During cycle 1 of Ven+Aza treatment, pATR further increased in these refractory cells, potentially reflecting treatment-induced signaling or preferential survival of pATR-high blasts. ATR is a key regulator of the DNA damage and replication stress pathway, which promotes cell cycle arrest, DNA repair, and survival through CHK1-dependent signaling ^43^. We have previously demonstrated in AML cell lines with acquired venetoclax resistance that venetoclax treatment induced DNA damage without triggering cell death, potentially due to sublethal mitochondrial outer membrane permeabilization ^44^. These observations suggest that ATR signaling may support the survival of leukemic cells under treatment-induced stress. ATR inhibition has emerged as a promising therapeutic strategy in cancer, including AML, particularly when combined with DNA-damaging agents and HMAs ^45,46^. Especially those with *TP53*-mutated AML or myelodysplastic syndrome (MDS) have demonstrated enhanced sensitivity to ATR-based therapy ^47,48^. However, our data did not reveal a link between *TP53*-mut AML and elevated pATR, potentially due to the limited sample size.

We also found higher proportions of T cells, particularly CD4-positive and CD4 and CD8 double-negative T cells, as well as mature CD14-high monocytes and CD64-high monoblasts in patients who achieved CR, CRi or MLFS. Although monocytic differentiation has been associated with resistance, nine of the eleven patients (82%) with monocytic disease (FAB M4/M5) in our cohort responded to Ven+Aza. Four of these nine responders (44%) carried an *NPM1* mutation, which has been established to predict favorable outcomes even in the presence of monocytic disease ^49^. A single-cell RNA sequencing study linked higher lymphocyte abundance to favorable outcomes with venetoclax-based therapy ^50^. To our knowledge, our study is the first to report an association between a higher baseline proportion of CD3 DN T cells and clinical response. These rare T cells lack both CD4 and CD8 expression and exhibit clinically relevant immunoregulatory functions, including prevention of graft-versus-host disease ^51^. Venetoclax has also been shown to enhance the activation and anti-leukemic activity of CD3 DN T in AML *in vitro* ^40,42,52^. Interestingly, our Cox survival model identified increased NF-κB phosphorylation particularly in the CD3 DN T cells from patients with favorable survival outcomes. In fact, NF-κB signaling is essential for the maturation, activation, and cytotoxicity of T and NK cells ^35,53^. Pharmacological inhibition of NF-κB has led to impaired NK cell cytotoxicity, providing further mechanistic evidence ^53^. Together, these findings highlight the potential role of specific T cell states and their abundance associated with durable remission following Ven+Aza therapy, warranting further investigation.

Our longitudinal analysis of paired AML samples from initially responding patients revealed reduced B cells, differential T and NK cell remodeling, and increased surface expression of CD14, CD15, and CD56 on blasts at relapse. CD14 and CD15 are myeloid differentiation markers with CD14 commonly expressed on monocytes and CD15 on mature granulocytes, monocytes and granulocyte-monocyte progenitors. Aberrant CD15 expression on blasts has been identified in AML, which has been linked with an increased risk of relapse and poor survival outcomes ^54,55^. Likewise, CD56, a classical NK cell marker ^56^, has been found aberrantly expressed on blasts in aggressive disease, predicting poor outcomes also to Ven-based therapies ^57–61^. These phenotypic changes acquired at relapse may therefore indicate more differentiated and invasive characteristics of leukemic cells. Among lymphocyte populations, B cells are known to be particularly sensitive to venetoclax ^40,62,63^, and reduced B cell levels have been reported in patients with AML at relapse to Ven+Aza ^39^. Notably, patients with longitudinal data formed distinct clusters based on the change in T and NK cell cluster size during disease progression. Although these patterns were not significantly associated with survival outcomes in our cohort, they may reflect biologically distinct mechanisms of relapse related to immune mechanism that warrant investigation in larger longitudinal studies.

Despite being one of the largest longitudinal CyTOF studies of Ven+Aza treated AML to date, this study has several limitations that should be acknowledged. First, the CyTOF antibody panel was optimized for relatively broad immunophenotyping, limiting our ability to fully resolve the heterogeneity of AML blasts and immune cell subsets. In particular, the lack of functional T cell markers other than pNF-κB and pSTAT3/5 prevented us from characterizing different T cell activation and exhaustion states and their connection with treatment outcomes. Second, the study cohort comprised both newly diagnosed and previously treated R/R and sAML patients, introducing clinical heterogeneity that may complicate interpreting the results. Third, analyzing cell proportions and their dynamics over time are directly influenced by reductions in blast percentage, which, due to compositionality, increase the relative proportions of other cell types. Lastly, the findings of this study remain largely observational, and further experimental and functional validation is required to establish their biological and clinical relevance.

In conclusion, this study characterized the immunophenotypic and phosphoprotein landscape of AML over the course of Ven+Aza therapy, identifying clinically relevant markers of resistance. In particular, the association between elevated ATR phosphorylation in blasts and failure to respond supports further investigation of ATR-mediated DNA damage signaling and the therapeutic potential of ATR inhibition in venetoclax-refractory AML.

## Data Availability

Patient information are provided in the supplementary files. CyTOF data produced in the study are available upon reasonable request to the authors.

## Acknowledgements

We thank the patients, their families, physicians and study nurses for their contribution to the VenEx trial. We further acknowledge all members of the Gjertsen Lab, in particular, Reidun Kopperud, Nicolas Fuenzalida, and Mathias Brevik for their technical expertise with CyTOF data acquisition and analysis. The data was acquired using the CyTOF XT mass cytometer at the Flow & Mass Cytometry Core Facility, Department of Clinical Science, University of Bergen, Norway. This work was supported by funding from the Orion Research Foundation, Blood Disease Research Foundation, Finnish Hematology Association, Cancer Foundation Finland, Finnish Cultural Foundation, Jane & Aatos Erkko Foundation, Sigrid Juselius Foundation, and National Institutes of Health (NIH) under award number R01CA270210. Graphical illustrations were created using a BioRender.com license.

## Supplementary information

**Supplementary Table 1.** AML patient information.

**Supplementary Table 2.** Antibody panel for mass cytometry analysis.

**Supplementary Figure 1.** Modified gating strategy from Bagwell et al. ^30^ applied in CyTOF data pre-processing.

**Supplementary Figure 2. Unsupervised clustering and cell typing.** A) UMAP projection of cells according to cluster ID before manual cluster merging ID. B) UMAP plots for the 24 surface markers used in unsupervised clustering. C) FastPG cluster-specific median surface marker expression before manual merging. Combined clusters are annotated and outlined in blue. D) UMAP embedding of PB from AML patients and healthy donors. E) Spearman correlations of mass cytometry and clinical white blood counts (WBC)-derived proportions of total lymphocytes, neutrophils, monocytes, and basophils in AML PB samples.

**Supplementary Figure 3. Correlation of CyTOF data with clinical outcomes across different timepoints.** A) Baseline cluster proportions of responders and non-responders by AML subtype. B) Median phospho-ATR levels across cell populations. C) Kaplan-Meier survival analysis of AML patients split by early D0/D1 blast reduction ratio. Patients were dichotomized using optimized cut-offs determined by maximally selected rank statistics. Horizontal and vertical lines indicate median survival follow-up. P value was calculated using the log-rank test. E) Changes in intracellular protein expression between D0 vs D1 (left panel) and D0 vs D15 (right panel) in paired samples from responders and non-responders. Each point represents the median paired change in marker expression within a cell population. The x-axis indicates the mean paired difference, and the y-axis shows the –log10 false discovery rate (FDR). E) Log2 ratios of T and NK cell proportions (relapse vs pre-treatment) in paired BM samples from 32 AML patients with grouping according to AML subtype. ELN24, European Leukemia Net 2024; CR, Complete remission; CRi, Complete remission with incomplete hematologic recovery; CRh, Complete remission with partial hematologic recovery; MLFS, Morphologic leukemia-free state.

## Notes

### Competing Interest Statement

B.T.G. reports consultancy fees from AOP Orphan Pharmaceuticals GmbH, Astellas Pharma, AstraZeneca, Daiichi Sankyo, Delbert Pharma, Incyte, Jazz Pharmaceuticals, Johnson & Johnson, KinSea Lead Discovery AS, Kyowa Kirin, Mendus, MSD, Novartis, Otsuka Pharma, Sanofi, and Vivesto; research funding from Novartis; equity in Alden Cancer Therapy AS, Bjorgvin Therapeutic Group AS, Ha Biotech AS, Kinn Therapeutics AS, and Tres Biotech AS. C.A.H. has received research funding from Novartis and Oncopeptides for work unrelated to the present study and is a co-founder of Tarkka One Oy. M.V.K. reports honoraria from Servier, Astellas Pharma, Jazz Pharmaceuticals, Daiichi Sankyo, Sanofi, and Ascentage Pharma; consultancy fees from Proteina, Faron Pharmaceuticals, AbbVie, and Ferring Ventures; stock options in Faron Pharmaceuticals; divested equity in Tarkka One. All other authors declare no competing interests.

### Clinical Trial

NCT04267081

### Author Declarations

The study was approved by the Helsinki University Hospital Ethical Committee (HUS/3235/2019, HUS/6338/2023). The VenEx trial was registered at www.clinicaltrials.gov as NCT04267081.

