## supplemental Files for "Longitudinal CyTOF Profiling Identifies Immunophenotypic and Phosphoproteomic Changes in Acute Myeloid Leukemia Following Venetoclax plus Azacitidine Therapy"

### Supplementary Figure 1

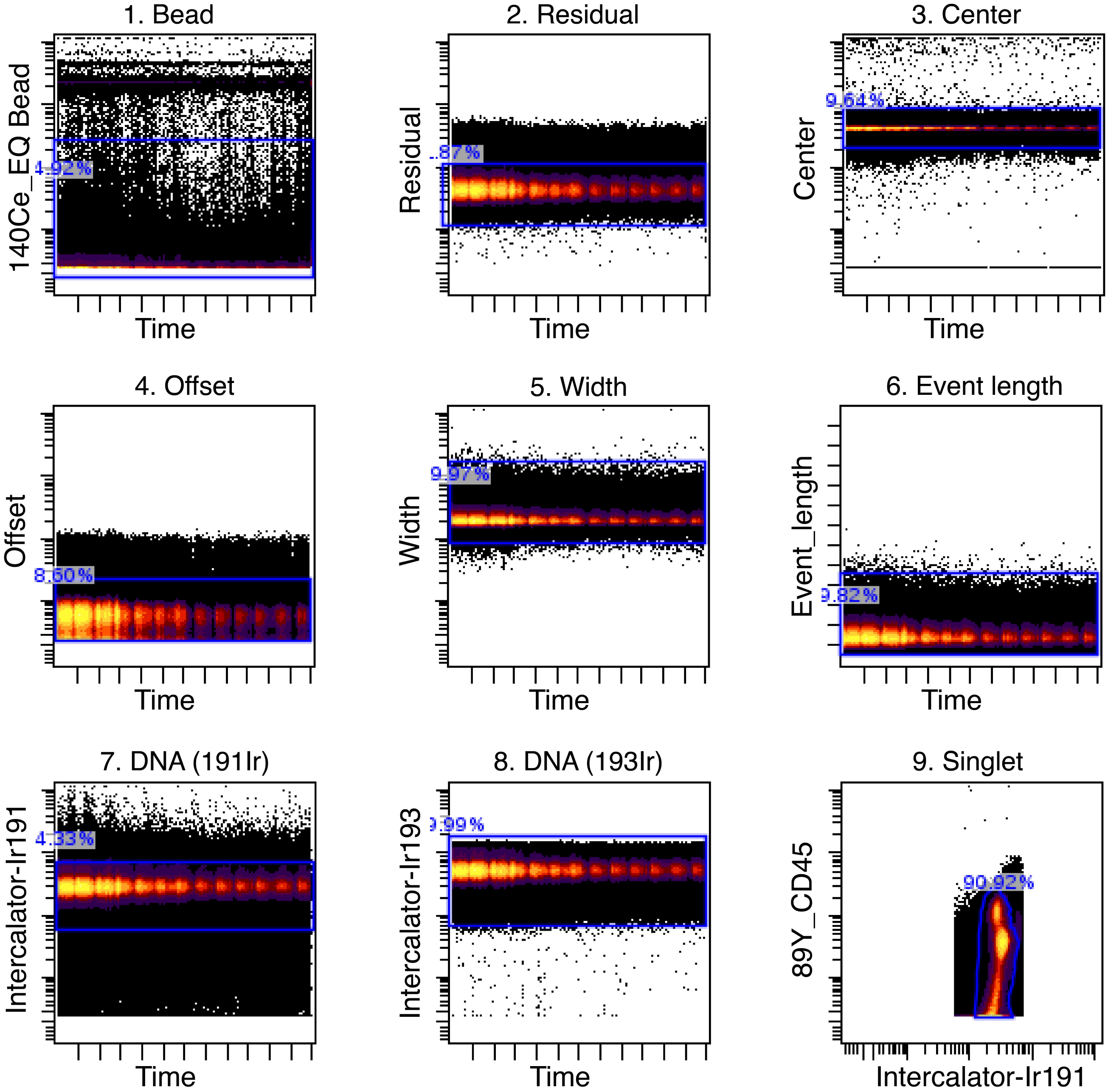

### Supplementary Figure 2

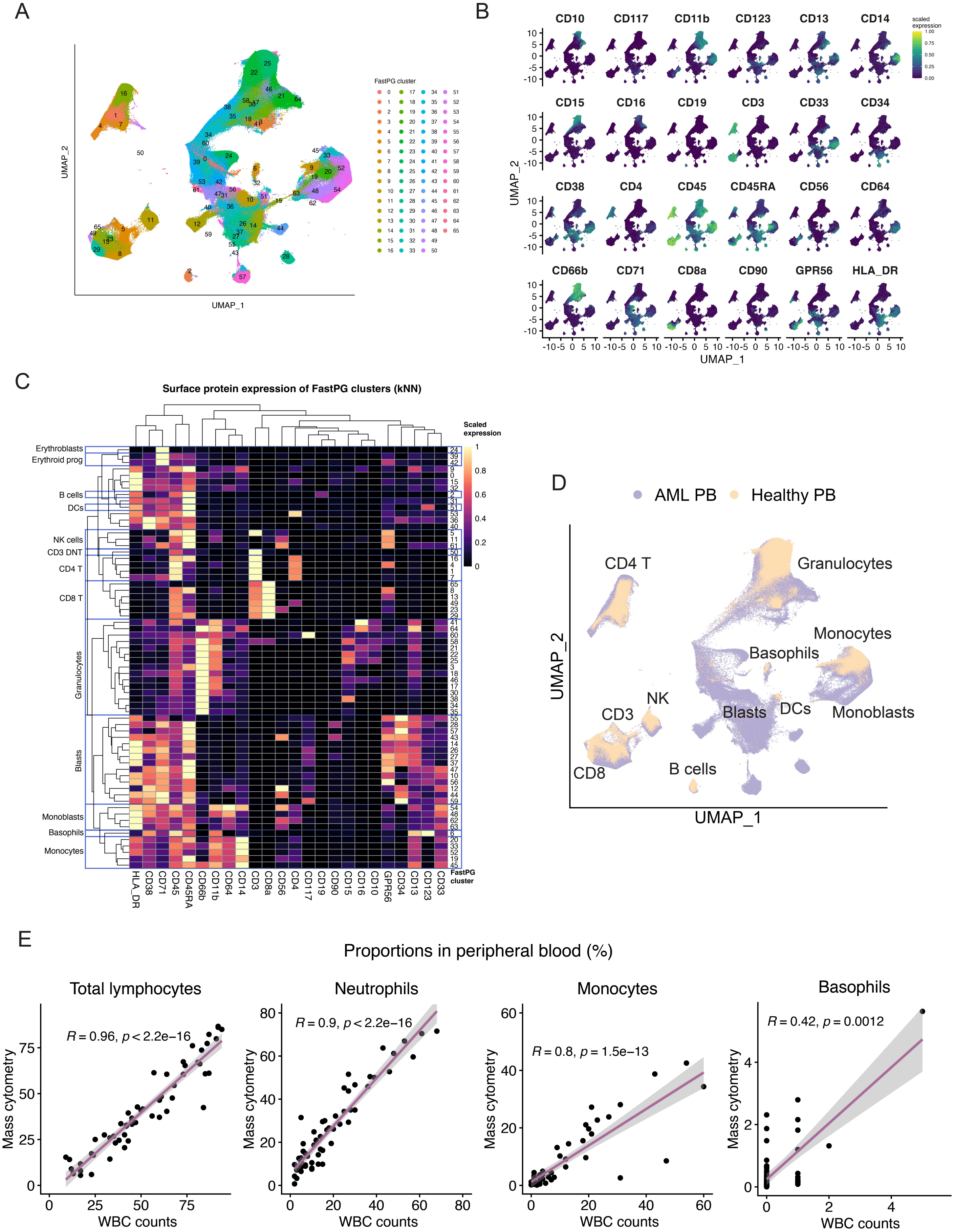

### Supplementary Figure 3

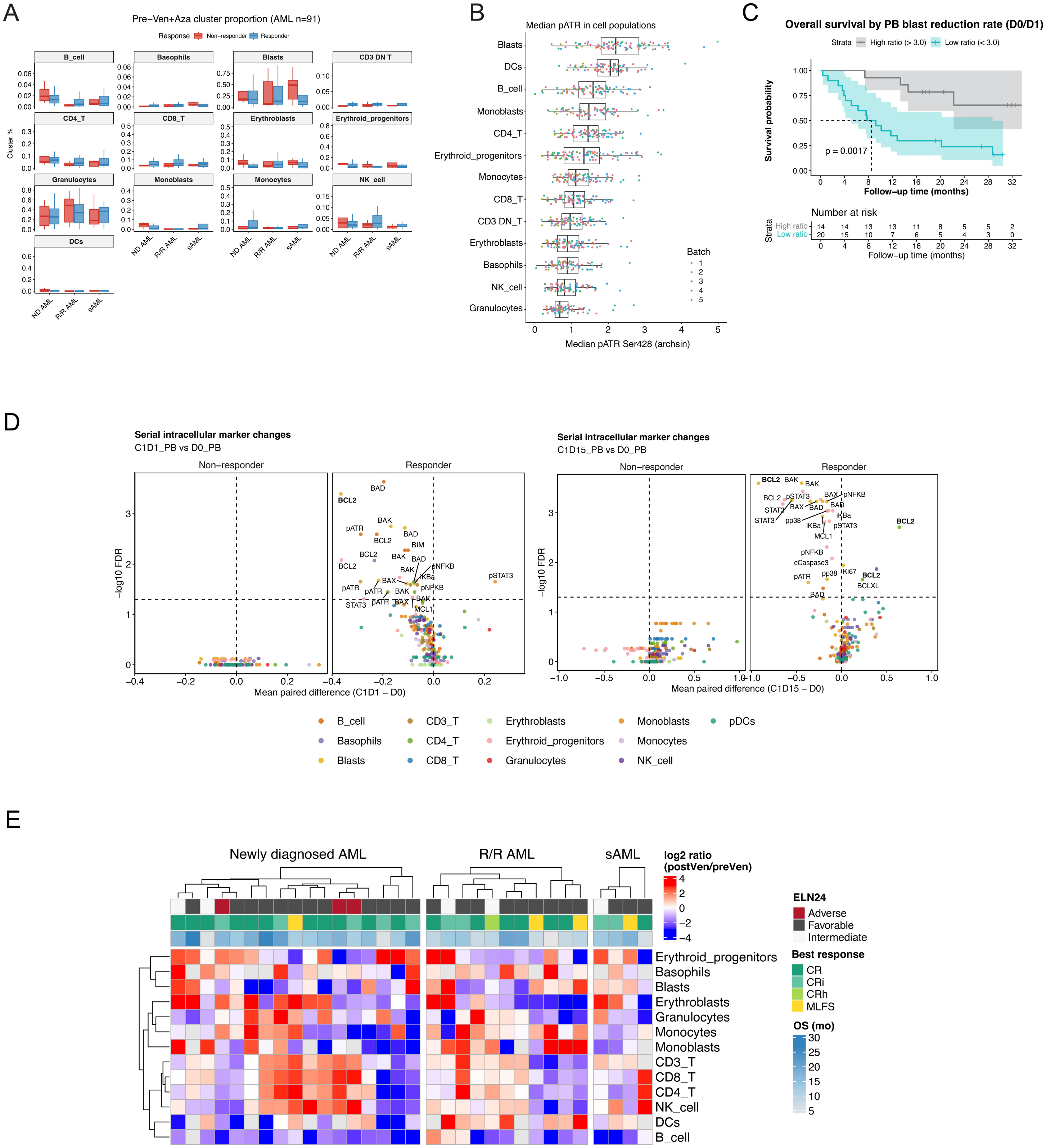

### Supplementary table 1. Summary of AML patient data

| Patient_id | CyTOF_Pre_VenAza | CyTOF_Post_VenAza | CyTOF_D0_PB | CyTOF_D1_PB | CyTOF_D15_PB | Pre_VenAza_sample | Pooled_response_VenAza | Best_response_VenAza | OS_time_months | Status | Disease_stage_at_time_of_VenAza | PFS_time_mo | IDH2 | IDH1 | SRSF2 | DNMT3A | TET2 | NPM1 | RUNX1 | NRAS | KRAS | FLT3_tkd | FLT3_itd | TP53 | Complex_karyotype | ELN24 |
|---|---|---|---|---|---|---|---|---|---|---|---|---|---|---|---|---|---|---|---|---|---|---|---|---|---|---|
| AML_1 | 1 | 0 | 0 | 0 | 0 | BM | Responder | MLFS | 12 | dead | sAML | NA | No | No | No | No | Yes | No | No | No | No | No | No | No | No | Favorable |
| AML_2 | 0 | 1 | 0 | 0 | 0 | NA | Responder | CR | NA | NA | Newly_diagnosed | NA | No | Yes | No | Yes | No | Yes | No | No | No | No | No | No | No | Favorable |
| AML_3 | 1 | 0 | 0 | 0 | 0 | BM | Non-responder | RD | NA | NA | sAML | NA | No | No | No | No | No | No | No | No | No | No | No | Yes | No | Adverse |
| AML_4 | 0 | 1 | 0 | 0 | 0 | NA | Responder | CR | 21.73333333 | dead | RR_AML | 17.8 | No | No | Yes | No | Yes | No | Yes | No | No | No | No | No | No | Favorable |
| AML_5 | 1 | 0 | 1 | 1 | 1 | BM | Responder | CR | 39.76666667 | alive | Newly_diagnosed | 36.9 | Yes | No | Yes | Yes | No | No | No | No | No | No | No | No | No | Favorable |
| AML_6 | 1 | 1 | 0 | 0 | 0 | BM | Responder | CR | 17.03333333 | alive | Newly_diagnosed | 12 | No | No | No | No | No | No | Yes | No | Yes | No | No | No | No | Intermediate |
| AML_7 | 1 | 0 | 0 | 0 | 0 | BM | Responder | CR | 22.1 | alive | sAML | 21.1 | Yes | No | No | No | No | No | Yes | No | No | No | No | No | No | Favorable |
| AML_8 | 1 | 0 | 0 | 0 | 0 | BM | Responder | CR | 4.566666667 | dead | Newly_diagnosed | 3.7 | No | No | No | No | Yes | No | No | Yes | No | No | No | No | No | Intermediate |
| AML_9 | 1 | 0 | 0 | 0 | 0 | BM | Non-responder | RD | 8.566666667 | dead | RR_AML | 0 | No | No | No | No | No | No | Yes | No | No | No | No | No | Yes | Favorable |
| AML_10 | 1 | 1 | 1 | 1 | 1 | BM | Responder | MLFS | 17.46666667 | alive | sAML | 7.7 | Yes | No | Yes | Yes | Yes | No | Yes | No | No | No | No | No | No | Favorable |
| AML_11 | 1 | 0 | 1 | 1 | 1 | PB | Responder | MLFS | 20.5 | alive | Newly_diagnosed | 17.7 | Yes | No | Yes | No | No | Yes | No | No | No | No | No | No | No | Favorable |
| AML_12 | 1 | 0 | 0 | 0 | 0 | BM | Responder | CRi | 21.46666667 | alive | RR_AML | 21.5 | Yes | No | Yes | No | No | No | Yes | No | No | No | No | No | No | Favorable |
| AML_13 | 1 | 1 | 0 | 0 | 0 | PB | Non-responder | RD | 3.166666667 | dead | RR_AML | 0 | No | No | No | No | No | No | No | No | No | No | No | Yes | Yes | Adverse |
| AML_14 | 1 | 0 | 0 | 0 | 0 | BM | Responder | CR | 17.73333333 | alive | Newly_diagnosed | 15.9 | Yes | No | No | No | No | No | No | No | No | No | No | No | No | Favorable |
| AML_15 | 1 | 1 | 1 | 1 | 1 | BM | Responder | CRi | 14.63333333 | dead | sAML | 7.8 | Yes | Yes | No | No | No | No | No | No | No | No | No | No | No | Favorable |
| AML_16 | 1 | 1 | 1 | 1 | 1 | BM | Responder | CR | 18.23333333 | alive | Newly_diagnosed | 16.4 | Yes | No | No | Yes | No | No | No | No | No | No | No | No | No | Favorable |
| AML_17 | 1 | 1 | 0 | 0 | 1 | BM | Responder | CRi | 5.433333333 | dead | Newly_diagnosed | 4.6 | No | No | No | Yes | Yes | No | No | No | No | No | No | No | No | Favorable |
| AML_18 | 1 | 0 | 1 | 1 | 1 | BM | Responder | MLFS | 28.73333333 | dead | Newly_diagnosed | 2.9 | No | No | Yes | No | No | No | No | No | No | No | No | No | No | Favorable |
| AML_19 | 1 | 0 | 0 | 0 | 0 | BM | Responder | CR | 13.33333333 | dead | Newly_diagnosed | 13.3 | No | No | No | No | No | No | No | No | No | No | No | No | No | Favorable |
| AML_20 | 1 | 0 | 0 | 0 | 0 | BM | Responder | CR | 39.6 | alive | RR_AML | 37 | Yes | No | No | No | No | No | No | No | No | No | No | No | No | Favorable |
| AML_21 | 1 | 1 | 0 | 0 | 0 | BM | Responder | CR | 17.5 | dead | Newly_diagnosed | 14.6 | No | No | No | No | No | No | No | No | No | No | No | Yes | Yes | Adverse |
| AML_22 | 1 | 1 | 0 | 0 | 0 | BM | Responder | CRi | 21.1 | dead | Newly_diagnosed | 18 | No | Yes | Yes | Yes | No | No | No | No | No | No | No | No | No | Favorable |
| AML_23 | 1 | 1 | 0 | 0 | 0 | BM | Non-responder | RD | 4.733333333 | dead | sAML | 0 | No | Yes | No | Yes | No | No | No | No | No | No | No | No | No | Favorable |
| AML_24 | 1 | 1 | 1 | 1 | 1 | BM | Responder | CR | 6.266666667 | dead | sAML | 4.2 | Yes | No | No | Yes | No | No | No | No | No | No | No | No | No | Favorable |
| AML_25 | 1 | 1 | 1 | 1 | 1 | BM | Non-responder | RD | 3.633333333 | dead | sAML | 0 | No | No | No | No | Yes | No | No | Yes | No | No | No | No | No | Intermediate |
| AML_26 | 1 | 1 | 1 | 0 | 0 | PB | Responder | CRi | 11.53333333 | dead | Newly_diagnosed | 8.2 | No | No | No | No | Yes | No | No | No | No | No | No | Yes | Yes | Adverse |
| AML_27 | 1 | 0 | 0 | 0 | 0 | BM | Responder | CR | 37.83333333 | alive | Newly_diagnosed | 37.8 | No | Yes | No | Yes | No | No | No | No | No | No | No | Yes | No | Adverse |
| AML_28 | 1 | 1 | 0 | 0 | 0 | BM | Non-responder | RD | 2.966666667 | dead | RR_AML | 0 | No | No | No | No | No | No | No | No | No | No | No | Yes | Yes | Adverse |
| AML_29 | 1 | 0 | 1 | 1 | 0 | BM | Non-responder | RD | 0.366666667 | dead | RR_AML | 0 | No | No | No | Yes | Yes | Yes | No | No | No | No | No | No | No | Favorable |
| AML_30 | 1 | 1 | 1 | 1 | 1 | BM | Responder | CRi | 22.23333333 | dead | Newly_diagnosed | 14 | No | No | No | No | Yes | Yes | No | No | No | Yes | No | No | No | Favorable |
| AML_31 | 1 | 1 | 1 | 0 | 1 | BM | Non-responder | RD | 4.3 | dead | RR_AML | 0 | No | No | No | No | No | No | No | No | No | No | No | No | No | Favorable |
| AML_32 | 1 | 0 | 1 | 1 | 1 | BM | Responder | CR | 31.9 | alive | sAML | 12 | No | No | Yes | Yes | Yes | No | Yes | No | No | Yes | No | No | No | Favorable |
| AML_33 | 1 | 1 | 1 | 1 | 1 | BM | Non-responder | RD | 7.766666667 | dead | sAML | 0 | No | No | No | No | No | No | Yes | No | No | No | No | No | No | Favorable |
| AML_34 | 1 | 0 | 0 | 0 | 0 | BM | Responder | MLFS | 6.4 | dead | Newly_diagnosed | 4.1 | No | No | No | No | No | No | No | No | No | No | Yes | No | No | Intermediate |
| AML_35 | 1 | 1 | 1 | 1 | 1 | BM | Non-responder | RD | 1.233333333 | dead | RR_AML | 0 | No | No | No | Yes | No | Yes | No | No | No | No | Yes | No | No | Intermediate |
| AML_36 | 1 | 1 | 0 | 0 | 0 | PB | Non-responder | RD | 1.666666667 | dead | sAML | 0 | No | Yes | Yes | No | Yes | No | Yes | No | No | No | No | No | No | Favorable |
| AML_37 | 1 | 0 | 0 | 0 | 0 | BM | Non-responder | RD | 3.5 | dead | Newly_diagnosed | 0 | No | No | No | No | No | No | No | No | No | No | No | No | No | Favorable |
| AML_38 | 1 | 1 | 0 | 0 | 0 | BM | Non-responder | RD | 8.966666667 | dead | RR_AML | 0 | Yes | No | No | No | No | No | No | No | No | No | Yes | No | No | Intermediate |
| AML_39 | 1 | 1 | 0 | 0 | 0 | BM | Non-responder | RD | 10.26666667 | dead | RR_AML | 0 | No | No | No | No | No | No | No | No | No | No | No | Yes | Yes | Adverse |
| AML_40 | 1 | 0 | 1 | 1 | 1 | BM | Responder | CR | 28.93333333 | alive | Newly_diagnosed | 8.2 | Yes | No | No | Yes | No | No | No | No | No | No | No | No | No | Favorable |
| AML_41 | 1 | 1 | 0 | 0 | 0 | BM | Responder | CR | 15.63333333 | alive | Newly_diagnosed | 8.2 | Yes | No | Yes | No | No | No | No | No | No | No | No | No | No | Favorable |
| AML_42 | 1 | 1 | 1 | 1 | 1 | BM | Responder | MLFS | 9.233333333 | dead | RR_AML | 3.5 | No | No | Yes | No | No | No | Yes | No | No | No | No | No | No | Favorable |
| AML_43 | 1 | 1 | 0 | 0 | 0 | BM | Responder | CRh | 9.1 | dead | RR_AML | 2.8 | Yes | No | No | Yes | No | No | No | No | No | No | Yes | No | No | Intermediate |
| AML_44 | 1 | 0 | 1 | 1 | 0 | BM | Responder | CRi | 7.4 | dead | RR_AML | 6.9 | Yes | No | Yes | No | Yes | No | Yes | No | No | No | No | No | No | Favorable |
| AML_45 | 1 | 0 | 0 | 0 | 0 | BM | Responder | MLFS | 7.133333333 | dead | RR_AML | 4.9 | Yes | No | Yes | No | No | Yes | No | No | No | No | No | No | No | Favorable |
| AML_46 | 1 | 1 | 0 | 0 | 0 | BM | Responder | CRi | 13 | dead | sAML | 9.8 | No | No | No | No | No | No | No | Yes | No | No | No | No | No | Intermediate |
| AML_47 | 1 | 0 | 1 | 1 | 1 | BM | Responder | CR | 32.5 | alive | Newly_diagnosed | 32.5 | No | No | No | No | No | Yes | No | No | Yes | No | No | No | No | Intermediate |
| AML_48 | 1 | 0 | 0 | 0 | 0 | BM | Responder | CR | 2.833333333 | dead | Newly_diagnosed | 2.6 | No | No | No | Yes | No | Yes | No | No | No | No | No | No | No | Favorable |
| AML_49 | 1 | 0 | 1 | 1 | 1 | BM | Responder | CR | 31.26666667 | alive | Newly_diagnosed | 28.4 | No | No | No | Yes | No | Yes | No | No | No | No | No | No | No | Favorable |
| AML_50 | 1 | 1 | 0 | 0 | 0 | BM | Responder | CR | 12.76666667 | dead | Newly_diagnosed | 10 | No | No | No | No | No | No | No | No | No | No | No | No | No | Favorable |
| AML_51 | 1 | 0 | 1 | 1 | 1 | BM | Responder | CR | 31.23333333 | alive | Newly_diagnosed | 28.9 | Yes | No | No | No | No | Yes | No | No | No | No | No | No | No | Favorable |
| AML_52 | 1 | 0 | 0 | 0 | 0 | BM | Responder | MLFS | 15.23333333 | dead | RR_AML | 15.2 | Yes | No | No | No | No | Yes | No | No | No | No | No | No | No | Favorable |
| AML_53 | 1 | 1 | 0 | 0 | 0 | BM | Non-responder | RD | 3.733333333 | dead | RR_AML | 0 | No | No | No | No | No | No | Yes | No | No | Yes | No | No | No | Favorable |
| AML_54 | 1 | 1 | 1 | 1 | 1 | BM | Responder | CR | 5.133333333 | dead | Newly_diagnosed | 4.7 | Yes | No | Yes | No | No | No | Yes | No | No | Yes | Yes | No | No | Intermediate |
| AML_55 | 1 | 0 | 0 | 0 | 0 | BM | Responder | MLFS | 3.466666667 | dead | RR_AML | 2.8 | No | No | No | Yes | No | No | No | No | No | No | No | No | No | Favorable |
| AML_56 | 1 | 0 | 1 | 1 | 0 | BM | Responder | CR | 30.43333333 | alive | Newly_diagnosed | 27.9 | Yes | No | No | Yes | No | No | No | No | No | No | No | No | No | Favorable |
| AML_57 | 1 | 1 | 0 | 0 | 0 | BM | Non-responder | RD | 3.7 | dead | RR_AML | 0 | Yes | No | Yes | No | No | No | No | Yes | No | No | Yes | No | No | Intermediate |
| AML_58 | 1 | 0 | 0 | 0 | 0 | BM | Responder | CR | 8.766666667 | dead | Newly_diagnosed | 8.3 | No | No | No | No | No | No | No | No | No | No | No | No | Yes | Favorable |
| AML_59 | 1 | 0 | 0 | 0 | 0 | BM | Responder | CR | 30.33333333 | alive | Newly_diagnosed | 29 | No | No | No | Yes | No | Yes | No | Yes | No | No | Yes | No | No | Intermediate |
| AML_60 | 1 | 0 | 1 | 1 | 0 | BM | Responder | CRi | 10.13333333 | dead | RR_AML | 8.2 | No | No | No | Yes | No | Yes | No | Yes | No | No | No | Yes | Yes | Adverse |
| AML_61 | 1 | 0 | 0 | 0 | 0 | BM | Responder | CR | 37.33333333 | alive | Newly_diagnosed | 37.3 | Yes | No | No | Yes | No | No | No | Yes | No | No | No | No | No | Intermediate |
| AML_62 | 1 | 1 | 0 | 0 | 0 | BM | Responder | CRi | 13.8 | dead | RR_AML | 5.4 | No | Yes | Yes | No | No | No | Yes | No | No | No | No | No | No | Favorable |
| AML_63 | 1 | 0 | 0 | 0 | 0 | BM | Responder | CR | 29.36666667 | alive | Newly_diagnosed | 26.1 | No | No | No | No | No | No | Yes | No | No | No | No | No | No | Favorable |
| AML_64 | 1 | 0 | 0 | 0 | 0 | BM | Responder | CR | 28.26666667 | alive | Newly_diagnosed | 26.8 | No | No | No | Yes | No | No | No | No | No | No | No | No | No | Favorable |
| AML_65 | 1 | 0 | 0 | 0 | 0 | BM | Responder | CR | 27.33333333 | alive | Newly_diagnosed | 22 | No | No | No | Yes | No | No | No | No | No | No | No | No | No | Favorable |
| AML_66 | 1 | 1 | 1 | 1 | 1 | BM | Non-responder | RD | 2.933333333 | dead | Newly_diagnosed | 0 | No | No | No | No | No | No | No | No | No | No | No | No | No | Favorable |
| AML_67 | 1 | 0 | 0 | 0 | 0 | BM | Responder | CRi | 27.16666667 | alive | RR_AML | 26 | No | No | No | Yes | Yes | Yes | No | No | No | No | No | No | No | Favorable |
| AML_68 | 1 | 1 | 1 | 1 | 1 | BM | Responder | MLFS | 7.6 | dead | RR_AML | 4.2 | No | Yes | No | Yes | Yes | No | No | No | No | No | No | No | No | Favorable |
| AML_69 | 1 | 1 | 0 | 0 | 0 | BM | Responder | CR | 26.23333333 | alive | Newly_diagnosed | 23.2 | Yes | No | No | Yes | No | No | No | No | No | No | No | No | No | Favorable |
| AML_70 | 1 | 1 | 1 | 1 | 1 | BM | Responder | CR | 26.9 | alive | Newly_diagnosed | 26.7 | No | No | No | No | No | No | No | No | No | No | No | No | No | Favorable |
| AML_71 | 1 | 1 | 0 | 0 | 0 | BM | Responder | CR | 9.133333333 | dead | RR_AML | 7.5 | Yes | No | No | No | No | No | Yes | No | No | No | No | No | No | Favorable |
| AML_72 | 1 | 1 | 0 | 0 | 0 | BM | Non-responder | RD | 2.066666667 | dead | Newly_diagnosed | 0 | Yes | No | No | Yes | No | Yes | No | No | No | No | Yes | No | No | Intermediate |
| AML_73 | 1 | 1 | 1 | 1 | 1 | BM | Responder | CR | 20.2 | dead | RR_AML | 11 | Yes | No | No | No | No | No | No | No | No | No | No | No | No | Favorable |
| AML_74 | 1 | 0 | 0 | 0 | 0 | BM | Responder | CR | 25.26666667 | alive | Newly_diagnosed | 22.6 | Yes | No | Yes | No | No | Yes | No | No | No | No | No | No | No | Favorable |
| AML_75 | 1 | 1 | 0 | 0 | 0 | BM | Responder | CRi | 16.4 | dead | Newly_diagnosed | 10.3 | No | No | No | No | No | No | No | No | No | No | No | Yes | Yes | Adverse |
| AML_76 | 1 | 1 | 0 | 0 | 0 | BM | Responder | CR | 7.633333333 | dead | RR_AML | 4.4 | No | No | No | No | Yes | No | No | No | No | No | No | No | No | Favorable |
| AML_77 | 1 | 1 | 1 | 1 | 1 | BM | Responder | CR | 12.8 | dead | Newly_diagnosed | 11.2 | No | No | No | Yes | No | No | Yes | No | No | No | No | No | No | Favorable |
| AML_78 | 1 | 1 | 0 | 0 | 0 | BM | Responder | CRi | 12.7 | dead | RR_AML | 6.6 | No | No | No | Yes | No | Yes | No | Yes | No | No | No | No | No | Intermediate |
| AML_79 | 1 | 0 | 1 | 1 | 0 | BM | Responder | CR | 20.6 | alive | RR_AML | 3.8 | Yes | No | No | No | No | No | No | No | No | No | No | No | No | Favorable |
| AML_80 | 1 | 1 | 0 | 0 | 0 | BM | Responder | CR | 8.3 | dead | RR_AML | 7.5 | No | No | No | Yes | Yes | No | No | No | No | No | No | No | No | Favorable |
| AML_81 | 1 | 0 | 0 | 0 | 0 | BM | Responder | CR | 23.8 | alive | Newly_diagnosed | 21.7 | No | Yes | No | No | No | No | No | No | No | No | No | No | No | Favorable |
| AML_82 | 1 | 1 | 1 | 1 | 1 | BM | Responder | CR | 3.9 | dead | RR_AML | 2.9 | Yes | No | No | No | No | No | No | No | No | No | No | No | No | Favorable |
| AML_83 | 1 | 0 | 0 | 0 | 0 | BM | Responder | CRh | 13.36666667 | dead | sAML | 5.1 | Yes | No | Yes | No | No | No | No | Yes | No | No | No | No | No | Intermediate |
| AML_84 | 1 | 0 | 0 | 0 | 0 | BM | Responder | CRi | 24.16666667 | alive | Newly_diagnosed | 20.9 | No | No | No | Yes | No | Yes | No | No | No | No | No | No | No | Favorable |
| AML_85 | 1 | 1 | 0 | 0 | 0 | BM | Responder | CR | 15.53333333 | dead | Newly_diagnosed | 10.5 | No | No | No | Yes | Yes | No | No | No | No | No | No | No | No | Favorable |
| AML_86 | 1 | 0 | 0 | 0 | 0 | BM | Responder | MLFS | 12.9 | dead | Newly_diagnosed | 12.9 | No | No | Yes | No | Yes | No | Yes | No | No | No | No | No | No | Favorable |
| AML_87 | 1 | 0 | 1 | 1 | 1 | BM | Responder | MLFS | 19.16666667 | alive | sAML | 3.6 | No | No | Yes | No | Yes | No | No | Yes | No | No | No | No | No | Intermediate |
| AML_88 | 1 | 1 | 0 | 0 | 0 | BM | Non-responder | RD | 4.433333333 | dead | Newly_diagnosed | 0 | No | No | No | No | No | No | No | No | No | No | No | Yes | Yes | Adverse |
| AML_89 | 1 | 1 | 0 | 0 | 0 | BM | Responder | CR | 19.73333333 | dead | RR_AML | 13.5 | No | No | Yes | No | No | No | Yes | No | No | No | No | No | No | Favorable |
| AML_90 | 1 | 1 | 1 | 1 | 1 | BM | Responder | CR | 13.33333333 | dead | Newly_diagnosed | 9.1 | No | No | No | Yes | No | No | Yes | No | No | No | No | No | No | Favorable |
| AML_91 | 1 | 0 | 1 | 1 | 1 | BM | Responder | MLFS | 4.166666667 | dead | RR_AML | 3 | No | No | No | No | Yes | No | No | No | No | No | No | No | No | Favorable |
| AML_92 | 1 | 1 | 1 | 1 | 1 | BM | Responder | MLFS | 11.73333333 | dead | Newly_diagnosed | 7.2 | No | No | Yes | No | Yes | Yes | No | No | No | No | No | No | No | Favorable |
| AML_93 | 1 | 0 | 1 | 1 | 1 | BM | Responder | CR | 17.03333333 | alive | Newly_diagnosed | 2.8 | Yes | No | No | No | No | Yes | No | Yes | No | Yes | No | No | No | Intermediate |

**Supplementary table 2.** Antibody panel for mass cytometry analysis

| Isotope Mass | Metal | Clone | Antibody | Type | Dilution | Catalog no | Company | Conjugation status |
|---|---|---|---|---|---|---|---|---|
| 89 | Y | HI30 | CD45 | cell surface | 800 | 3089003B | Fluidigm | pre-conjugated |
| 111 | Cd | UCHT1 | CD3 | cell surface | 400 | 300443 | Biolegend | pre-conjugated in-house |
| 112 | Cd | 6H6 | CD123 | cell surface | 150 | 306027 | Biolegend | pre-conjugated |
| 113 | In | 581 | CD34 | cell surface | 150 | 343531 | Biolegend | conjugated in-house |
| 114 | Cd | G10F5 | CD66b | cell surface | 600 | 305105 | Biolegend | pre-conjugated in-house |
| 116 | Cd | L243 | HLA-DR | cell surface | 200 | 307605 | Biolegend | pre-conjugated in-house |
| 141 | Pr | HIB19 | CD19 | cell surface | 800 | B318939 | Biolegend | pre-conjugated in-house |
| 143 | Nd | 104D2 | CD117 (ckit) | cell surface | 400 | 3143001B | Standard Biotools | pre-conjugated |
| 144 | Nd | HIT2 | CD38 | cell surface | 800 | 3144014B | Fluidigm | pre-conjugated |
| 145 | Nd | RPA-T4 | CD4 | cell surface | 400 | 3145001B | Fluidigm | pre-conjugated |
| 146 | Nd | 10.1 | CD64 | cell surface | 400 | 3146006B | Fluidigm | pre-conjugated |
| 148 | Nd | 3G8 | CD16 | cell surface | 100 | 3148004B | Fluidigm | pre-conjugated |
| 151 | Eu | HI10a | CD10 | cell surface | 400 | 3156001B | Fluidigm | conjugated in-house |
| 152 | Sm | WM15 | CD13 | cell surface | 200 | 3152003C | Fluidigm | pre-conjugated |
| 155 | Gd | HI100 | CD45RA | cell surface | 100 | 304143 | Biolegend | pre-conjugated in-house |
| 157 | Gd | HIT8a | CD8a | cell surface | 800 | 300911 | Biolegend | pre-conjugated in-house |
| 160 | Gd | RMO52 | CD14 | cell surface | 400 | 31600B | Fluidigm | pre-conjugated |
| 163 | Dy | WM53 | CD33 | cell surface | 800 | 3163023B | Standard Biotools | pre-conjugated |
| 165 | Ho | CG4 | GPR56 | cell surface | 200 | 358202 | Biolegend | conjugated in-house |
| 168 | Er | OKT-9 | CD71 | cell surface | 200 | 3168014B | Fluidigm | pre-conjugated |
| 172 | Yb | W6D3 | CD15 | cell surface | 200 | 323035 | Biolegend | pre-conjugated in-house |
| 174 | Yb | 5 E10 | CD90 | cell surface | 100 | 328129 | Biolegend | conjugated in-house |
| 176 | Yb | NCAM 16.2 | CD56 | cell surface | 200 | 3176008B | Standard Biotools | pre-conjugated |
| 209 | Bi | ICRF44 | CD11b | cell surface | 200 | 3209003B | Standard Biotools | pre-conjugated |
| 142 | Nd | D3E9 | cCaspase3 | intracellular | 200 | 3142004C | Fluidigm | pre-conjugated |
| 147 | Sm | 47 | pSTAT5 [Y694] | intracellular | 200 | 3150005A | Fluidigm | pre-conjugated |
| 149 | Sm | EPR21162 | pATR [s428] | intracellular | 100 | ab178407 | Abcam | conjugated in-house |
| 150 | Nd | Y37 | MCL-1 | intracellular | 100 | ab32087 | Abcam | conjugated in-house |
| 153 | Eu | DO-7 | p53 | intracellular | 800 | 48818 | CST | pre-conjugated in-house |
| 154 | Sm | 2D2 | BAX | intracellular | 200 | ab212790 | Abcam | pre-conjugated in-house |
| 156 | Gd | D3F9 | p-p38 [T180/Y182] | intracellular | 200 | 3156002C | Fluidigm | pre-conjugated |
| 158 | Gd | 4/P-STAT3 | pSTAT3 [Y705] | intracellular | 100 | 3158005A | Fluidigm | pre-conjugated |
| 159 | Tb | E18 | BCL-XL | intracellular | 100 | ab199099 | Abcam | conjugated in-house |
| 161 | Dy | 124 (15071BF) | BCL-2 | intracellular | 400 | 15071 | CST | conjugated in-house |
| 162 | Dy | B56 | Ki67 | intracellular | 120 | 3162012C | Standard Biotools | pre-conjugated |
| 164 | Dy | L35A5 | ikBa | intracellular | 150 | 3164004A | Fluidigm | pre-conjugated |
| 166 | Er | K10-895.12.50 | pNFkB [S529] | intracellular | 400 | 3166006A | Fluidigm | pre-conjugated |
| 167 | Er | D13.14.4E | pERK1/2 [T202/Y204] | intracellular | 220 | 3167005C | Fluidigm | pre-conjugated in-house |
| 169 | Tm | Y208 | BAD | intracellular | 100 | ab32445 | Abcam | conjugated in-house |
| 170 | Er | Y36 | BIM | intracellular | 100 | ab170589 | Abcam | conjugated in-house |
| 171 | Yb | EP512Y | PUMA | intracellular | 3200 | ab33906 | Abcam | pre-conjugated in-house |
| 173 | Yb | 124H6 | STAT3 | intracellular | 1600 | 3173003A | Standard Biotools | pre-conjugated |
| 175 | Lu | Y164 | BAK | intracellular | 200 | ab220790 | Abcam | pre-conjugated in-house |
